# Routine journeys reveal geographical inequalities in access to hearing care in England

**DOI:** 10.64898/2026.12.03.26369553

**Authors:** Demin Hu, Laura Vaughan, Stephen Law, Kimon Krenz

## Abstract

Hearing loss affects millions of adults, particularly older people, for whom fitting and maintaining hearing aids requires repeated visits. Yet proximity-based urban policies such as the “15-minute city” rarely consider how vulnerable groups combine care with routine journeys. We compiled 2,679 hearing-care locations across England and modelled public-transport and walking journeys from 178,547 Census Output Areas. Adding hearing-care visits to routine grocery trips required a median two-minute detour, rising to 24 minutes when limited to shops within 15 minutes of home; correspondingly, estimated hearing need in poor-access areas rose from 6% to 37%. Under flexible shopping choice, poor access reflected unfeasible combined journeys in sparse areas and detours exceeding 30 minutes in denser neighbourhoods. Simulated expansion to 615 existing pharmacies and opticians reduced this baseline poor-access need by 62%, leaving the remainder largely unreachable. These findings reveal the potential and geographical limits of retail networks for supporting ongoing healthcare.

## Introduction

Healthcare access depends not only on where services are located but also on whether the journeys people can make to reach them are feasible. Research on proximity-based planning, including “15-minute city” research, has examined inequalities in access to routine amenities.^1^ It shows that a facility that appears close to home may still be difficult to reach, particularly for older people with limited mobility who are disproportionately affected by public-transport constraints.^2,3,4^ For those who rely on scheduled buses or help from others, reaching healthcare can depend on the available connections and on when an appointment can be attended. The problem is more consequential when healthcare requires repeat appointments. High streets and larger retail centres accommodate shops, workplaces and other amenities, creating opportunities to combine hearing-care appointments with routine journeys.

The WHO estimates that more than 700 million people worldwide will require hearing rehabilitation by 2050.^5^ In the United Kingdom, more than ten million people could benefit from hearing aids, although only approximately three million use them.^6^ For many patients, hearing-aid fitting is followed by adjustments, repairs and continuing support, some of which still requires in-person visits.^7^ Greater distance to follow-up audiology appointments has been associated with hearing-aid abandonment among older adults in Chile,^8^ while patients in Northumberland, UK, have also described long, complicated journeys to audiology appointments as barriers to accessing local support.^9^

England offers an informative national case for retail-integrated healthcare, combining universal public provision with more than a decade of commissioned commercial providers to fill in gaps in healthcare delivery. Adult hearing care is provided through the publicly funded National Health Service (NHS) hospital and trust clinics, commissioned community services and commercial providers – typically on high streets or larger retail centres. Since 2012, the NHS Any Qualified

Provider (AQP) scheme has allowed patients to choose among locally commissioned providers that meet NHS standards, including non-hospital organisations such as commercial opticians and pharmacies.^10^ An AQP evaluation highlighted patient choice and convenient community locations as being of particular benefit.^11^ Some NHS-funded hearing care is provided on high streets and in retail centres, where patients may combine appointments with routine errands (namely, trip chaining). Yet the concentration of providers in established retail destinations does not necessarily mean that people with the greatest need can reach them easily – despite this being a matter of policy: the most recent 10-year health plan for England promotes neighbourhood-based care, while the recent governmental high street strategy encourages the location of public services in town centres, closer to where “people live, work and shop”.^12,13^

Studies in England have examined geographical variation in hearing loss and barriers between recognising hearing difficulties and obtaining treatment.^14,15^ Other studies in England have assessed public-transport access to hospitals and general practices and the spatial availability of community pharmacies.^16,17^ Yet the distribution of hearing-care locations across England relative to need, and their accessibility by public transport and walking, remain poorly understood.

Conventional analysis of healthcare accessibility relates homes to providers through distance, journey time or supply relative to demand.^18^ For care requiring repeat visits, the journey may also need to fit around other activities. Research with older rural residents in the USA has related healthcare use to shopping, transport availability and other routine destinations,^19^ reflecting a longer tradition of time-geographical and trip-chaining research.^20,21^ A recent national study in South Korea has examined the potential to combine several routine activities using public transport.^22^ For hearing care, reaching a provider and fitting an appointment into a shopping journey pose different geographical problems. A provider surrounded by shops may be poorly connected to nearby residential areas, whereas a more distant provider may add little additional travel when the visit can be combined with a suitable routine journey such as to the shops. How readily hearing-care appointments can be combined with routine journeys across England remains unclear.

Here, we assess geographical inequalities in access to hearing care across England, considering both direct journeys to providers and the additional travel required to combine appointments with routine trips. We focus on grocery shopping, which accounted for approximately 56% of shopping trips – England’s most common trip purpose in 2024.^23,24^ We compiled a verified national inventory of hearing-care locations and estimated local adult hearing need from Health Survey for England screening prevalence and Census 2021 data.^25^ Using scheduled public transport and walking journeys from 178,547 Census Output Areas (OAs), small census areas treated here as neighbourhoods, we compare provision with estimated need and examine how access varies with grocery-destination choice and across places and populations. Finally, we simulate additional hearing-care provision at existing pharmacy and optician premises to assess how far these barriers might be reduced.

## Results

### Hearing-care provision is concentrated in denser areas and established retail centres

We identified 2,679 hearing-care locations across England in July 2026, including 2,086 commercial locations (such as Boots the Chemist), 529 public NHS hospital and trust clinics, and 109 independently operated NHS-commissioned community clinics. Some locations accommodate more than one provider group (Fig. 1b). Applying age-specific hearing-screening prevalence estimates to Census 2021 population data, we estimated that 6.48 million adults in England had hearing need (Fig. 1a).

**Figure 1.**
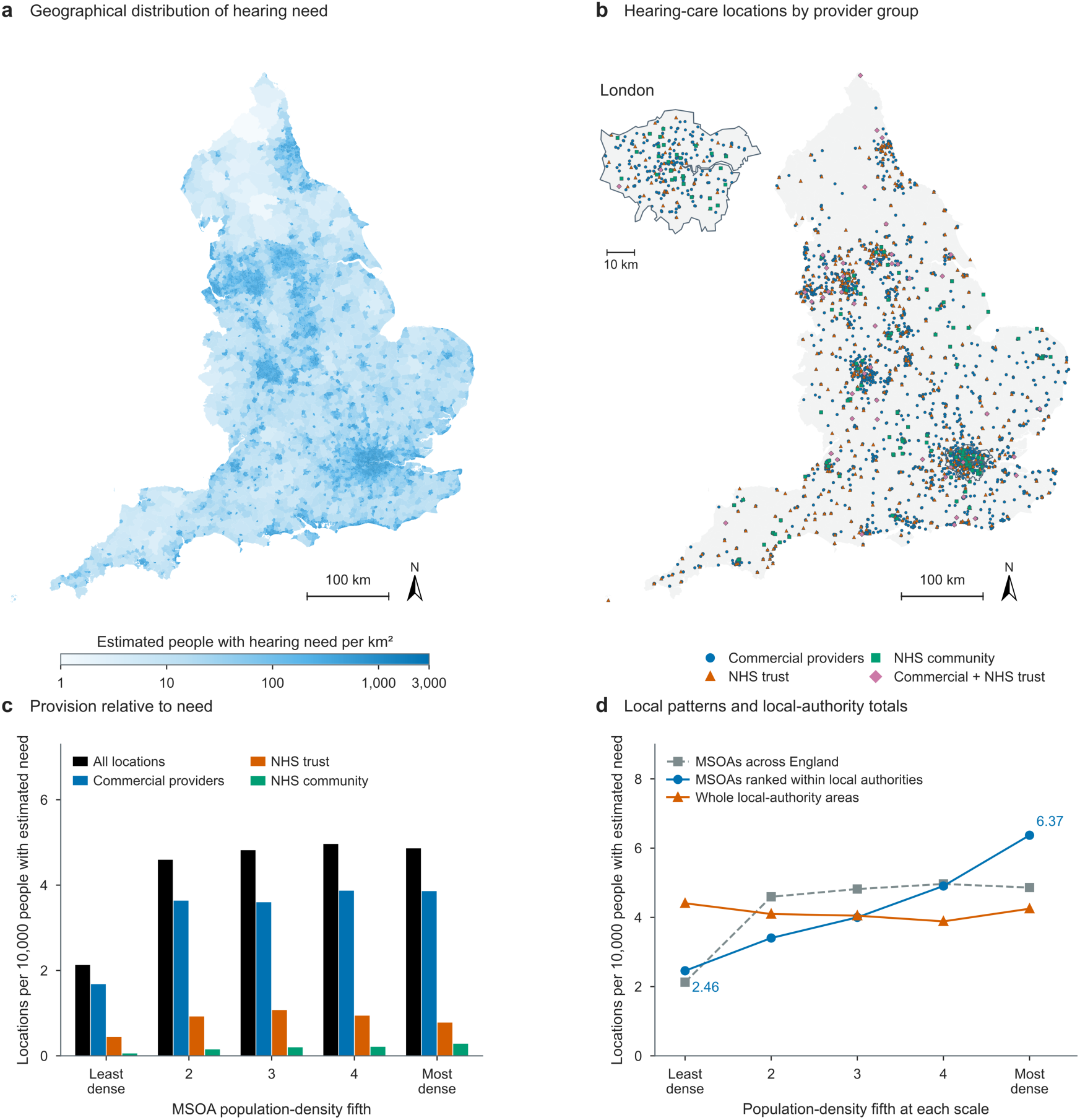
Geographical distribution of hearing need and hearing-care provision in England. (a) Estimated adults with hearing need per square kilometre in 6,856 Census 2021 MSOAs, shown on a logarithmic colour scale. (b) The 2,679 hearing-care locations, distinguishing commercial, NHS trust, independently operated NHS-commissioned community, and co-located commercial/NHS trust provision. The inset enlarges the London area. (c) Locations per 10,000 adults with estimated hearing need across national MSOA population-density fifths, for all unique locations and each provider group. (d) The same all-location measure across national MSOA fifths, MSOA fifths defined within each local authority district and pooled across England, and fifths of whole local authority districts.

The least densely populated fifth of England’s Middle Layer Super Output Areas (MSOAs), larger census areas comprising groups of OAs, accounted for 24.8% of estimated hearing need but only 12.8% of hearing-care locations. Commercial providers showed a similar gradient, with 1.68 locations per 10,000 people with estimated hearing need in the least densely populated fifth of MSOAs and 3.86 in the most densely populated fifth (Fig. 1c). Ranking MSOAs by population density within each local authority and pooling the corresponding fifths across England yielded 2.46 hearing-care locations per 10,000 adults with estimated need in the least dense group, compared with 6.37 in the most dense group (Fig. 1d). When whole local authorities were grouped by population density, however, the ratios for the least and most dense fifths were similar, at 4.41 and 4.25. Comparisons between whole local authorities thus obscured differences in provision between less and more densely populated MSOAs within them.

Seventy-six per cent of commercial provider locations were within 200 m of a mapped high street, compared with 30% of NHS trust clinics. Commercial services were present in 73% of town centres, 27% of small town centres and 10% of local centres (Table 1). At 80.2% of commercial locations, at least three routine destination types (i.e., grocery shops, pharmacies, post offices or general practices) were within a ten-minute walk, compared with 51.4% for NHS trust clinics and 76.1% for NHS community clinics.

**Table 1.** Commercial hearing-care provision across retail centres and individual high streets in England.

| **Place category** | **Total** | **With a commercial hearing-care location** | **%** |
|---|---|---|---|
| Regional Centre | 53 | 51 | 96.2 |
| Major District Centre | 46 | 32 | 69.6 |
| District Centre | 310 | 96 | 31.0 |
| Town Centre | 434 | 318 | 73.3 |
| Small Town Centre | 1,490 | 405 | 27.2 |
| Local Centre | 2,163 | 219 | 10.1 |
| **Total (listed categories)** | **4,496** | **1,121** | **24.9** |
| Individual high streets | 12,037 | 4,477 | 37.2 |

Source: OS/ONS High Streets and the July 2026 hearing-care location inventory.<sup>55,56</sup> A retail centre contains one or more high-street polygons. A centre was counted as having provision if at least one constituent polygon, buffered by 200 m, contained a commercial hearing-care location. Because buffered polygons overlap in dense centres, a single provider can lie within 200 m of multiple adjacent high-street polygons.

### Direct access does not capture the convenience of combined journeys

We modelled scheduled public-transport and walking journeys from a representative residential address in each of England’s 178,547 OAs. For departures between 11:00 and 12:00 on 16 September 2026, 173,031 OAs (96.9%) could reach a hearing-care location within the 90-minute routing limit, while 5,516 (3.1%) could not. Across all analysed OAs, 24.1% reached a location within 15 minutes (Fig. 2b). Among feasible OAs, median direct travel time was 23 minutes overall, 24 minutes for commercial providers and 36 minutes for NHS trust and community clinics combined (Fig. 2b).

**Figure 2.**
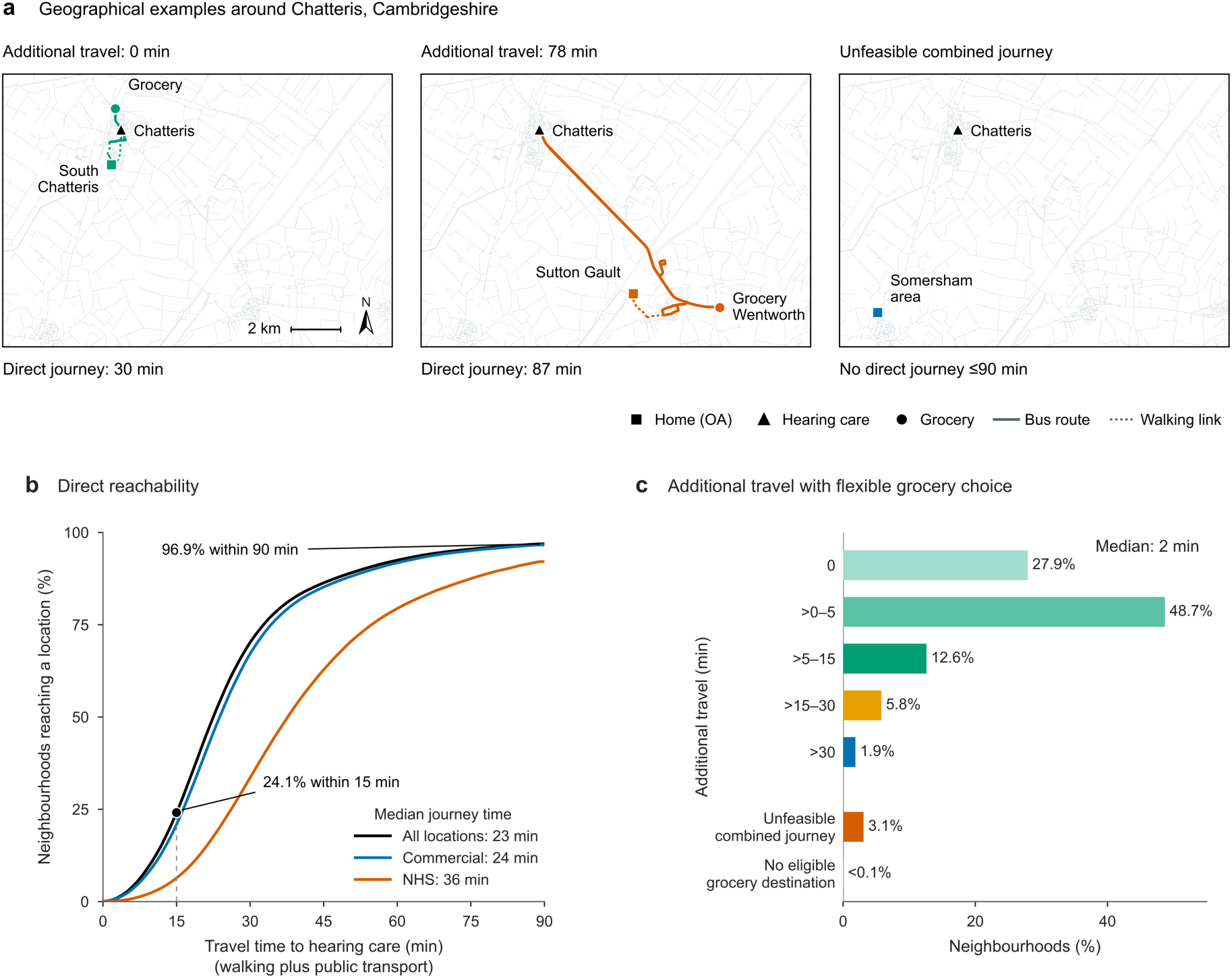
Direct reachability and opportunities to combine hearing care with shopping. (a) Three geographical examples centred on The Hearing Care Partnership at Selby & Taylor Opticians, Chatteris: south Chatteris (Output Area E00091355), Sutton Gault (E00091084) and the Somersham area (E00091795). Direct travel to the hearing-care location takes 30 and 87 minutes from south Chatteris and Sutton Gault, respectively; their minimum additional travel with flexible grocery choice is 0 and 78 minutes. From the Somersham area, neither a direct journey to hearing care nor a combined journey is feasible within the routing limits. Coloured paths illustrate geographical connections using Google Routes geometries;^47^ numeric travel times and detours come from the study’s R5 routing outputs. (b) Cumulative direct reachability by provider group, using walking plus public transport. The marked point indicates 24.1% of neighbourhoods reaching any hearing-care location within 15 minutes. In the reference window, 173,031 neighbourhoods (96.9%) could reach a hearing-care location within 90 minutes and 5,516 (3.1%) could not. (c) Additional-travel distribution with flexible grocery choice. Zero detours, positive travel bands, unfeasible combined journey and no eligible grocery destination are shown separately. Grocery-destination sensitivity is reported in Table 2.

Direct travel time does not, however, measure the additional journey required to fit hearing care into a shopping trip. For each OA, we calculated the minimum additional travel (detour) required to add a hearing-care visit to a supermarket or qualifying convenience-shop journey, compared with visiting the same shop alone, across candidate pairs and both visit orders (Methods). Because legs were routed independently, estimated detours describe potential travel rather than a continuous appointment itinerary. With flexible grocery choice, which imposed no additional home-to-shop travel-time restriction on candidate shops, the median detour was 2 minutes among OAs with a feasible combined journey. Across all analysed OAs, 76.6% required no more than 5 additional minutes, while no additional travel was required in 27.9% of OAs (Fig. 2c).

Around Chatteris in Cambridgeshire, for example, direct door-to-door journeys to The Hearing Care Partnership took 30 minutes from south Chatteris and 87 minutes from Sutton Gault (Fig. 2a). Combining the visit with grocery shopping required no extra travel from south Chatteris, where a candidate supermarket sits near the clinic, but 78 additional minutes from Sutton Gault, where all eligible candidate shops lay in nearer neighbourhoods. From the nearby Somersham area, neither a direct nor a combined journey was feasible within the routing limits.

Shops that allowed a hearing-care appointment to be added with the least extra travel were a median of 27 minutes from home, compared with 8 minutes for the nearest candidate shop. When grocery destinations were limited to within 25 minutes of home, the median detour among OAs with feasible combined journeys was 6 minutes; under a 15-minute journey limit, it was 24 minutes.

Comparing the same OAs with feasible combined journeys under flexible and 15-minute grocery choice gave a median within-OA increase of 20 minutes (Supplementary Fig. 1).

Across all OAs, the share requiring at most 15 extra minutes fell from 89.2% without an additional home-to-shop travel-time restriction to 55.8% (25-minute limit) and 29.2% (15-minute limit; Table 2). We defined poor access as an unfeasible combined journey or a detour exceeding 30 minutes, reporting OAs with reachable care but no eligible grocery destination separately. National estimated hearing need in poor-access OAs rose from 5.8% (flexible) to 27.1% (25-minute limit) and 37.4% (15-minute limit; Table 2), with 37.2% of OAs feasible in both scenarios crossing the 30-minute threshold (Supplementary Fig. 1). Growth in detours exceeding 30 minutes accounted for 98.7% of this net increase; under the 15-minute limit, OAs lacking an eligible grocery destination held a further 17.2% of national need (Supplementary Table 1).

**Table 2.** Additional travel for hearing care under alternative grocery-destination limits.

| **Grocery destination** | **Chosen shop, median min from home** | **Median detour (min)** | **OAs with detour ≤15 min (%)** | **Poor access (OAs)** | **Poor access (% of need)** | **No eligible grocery destination (OAs)** |
|---|---|---|---|---|---|---|
| Flexible grocery choice | 27 | 2 | 89.2 | 8,858 | 5.8 | 24 |
| Within 45 min | 26 | 2 | 80.2 | 20,136 | 13.6 | 3,750 |
| Within 30 min | 22 | 4 | 65.9 | 34,274 | 21.9 | 8,022 |
| Within 25 min | 20 | 6 | 55.8 | 43,408 | 27.1 | 10,379 |
| Within 20 min | 16 | 17 | 43.0 | 54,022 | 32.7 | 14,682 |
| Within 15 min | 12 | 24 | 29.2 | 63,474 | 37.4 | 25,667 |

OAs with reachable hearing care but no eligible grocery destination are excluded from poor access and reported separately.

### Geographical barriers affect different places and populations

Even with flexible grocery choice, 8,858 OAs (5.0%) had unfeasible combined journeys within the routing limits or required more than 30 minutes of additional travel. These OAs contained approximately 2.7 million residents, including 377,000 people with estimated hearing need, or 5.8% of the national total.

In 5,535 OAs (253,000 people with need), combined journeys were unfeasible at a median density of around 60 residents per km². The remaining 3,323 OAs (124,000 people with need) had feasible combined journeys requiring detours exceeding 30 minutes, at a much higher median density of 4,020 residents per km² (Figs. 3a and 4e) and a 43-minute median direct journey to hearing-care locations.

**Figure 3.**
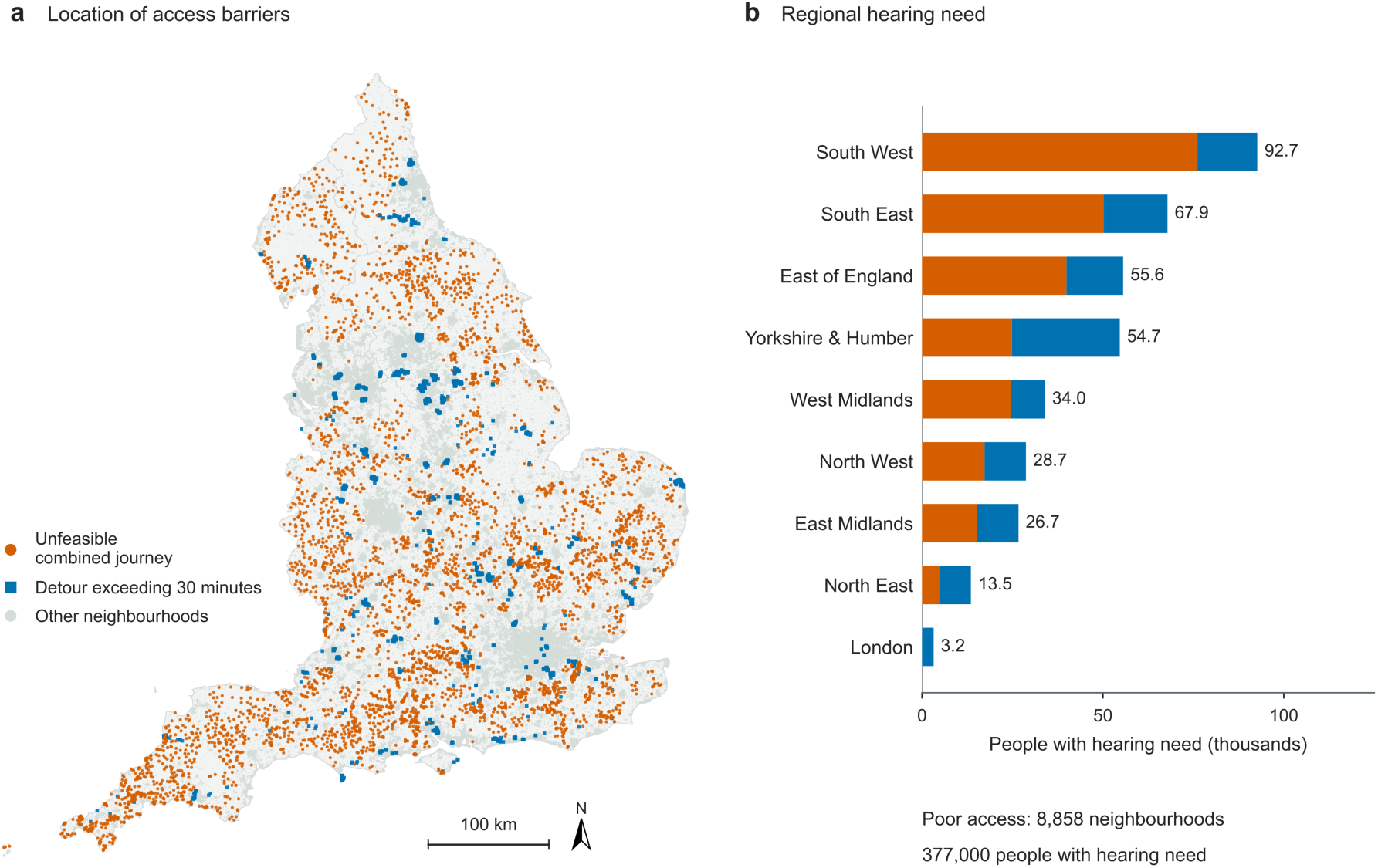
Geographical distribution of barriers to combining hearing care with shopping. (a) Each point represents an analysed Census 2021 Output Area at its representative residential location. Orange denotes unfeasible combined journeys (5,535 neighbourhoods); blue denotes detours exceeding 30 minutes (3,323). Together these form the poor-access category. Other analysed neighbourhoods are grey. (b) Estimated people with hearing need in each category, summed by region, with totals labelled in thousands.

**Figure 4.**
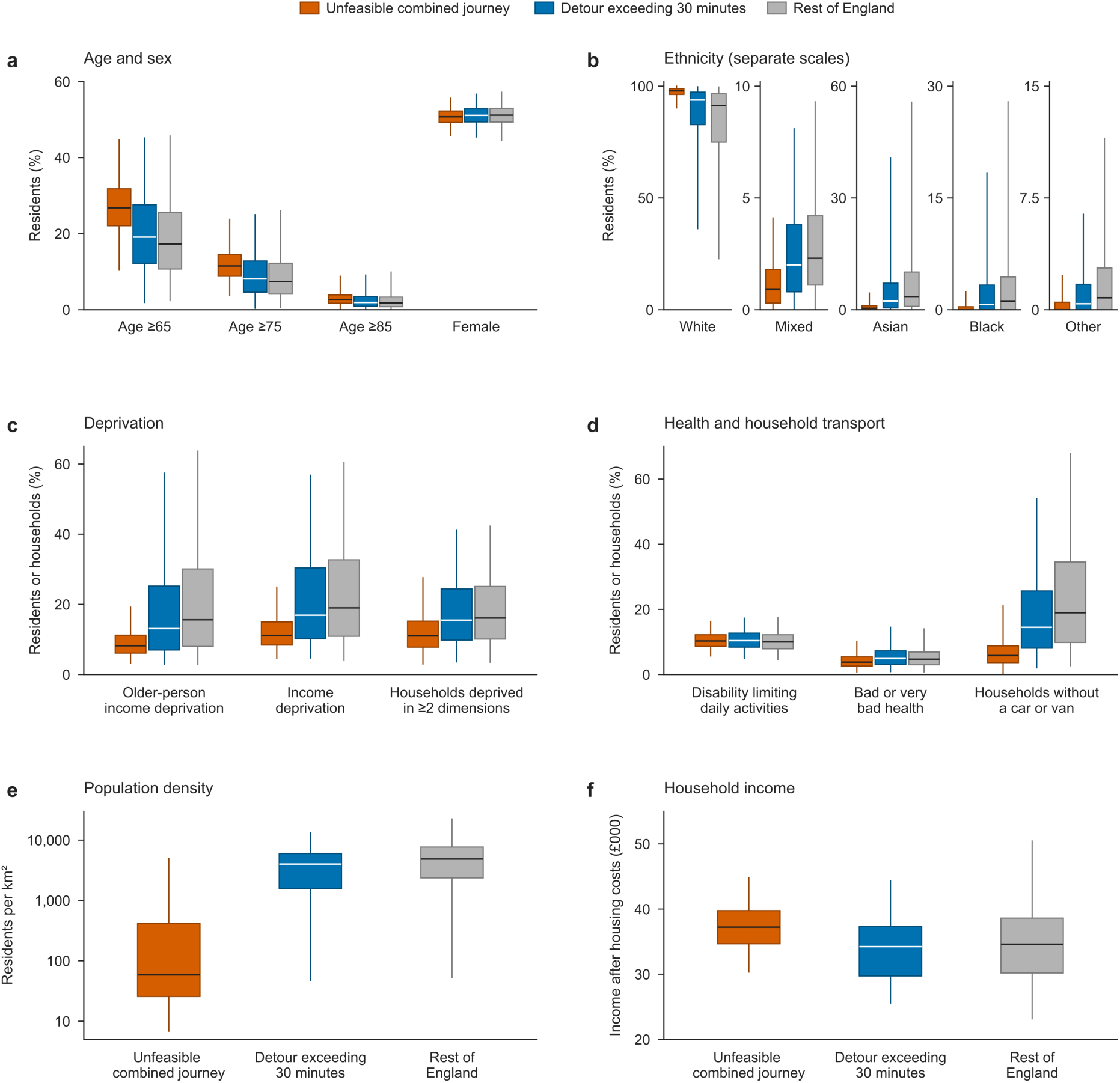
Neighbourhood population distributions across geographical access categories. (a) Age and sex. (b) Ethnicity, with separate percentage scales for each ethnic group. (c) Income and household deprivation. (d) Health and household transport. (e) Population density on a logarithmic scale. (f) Modelled household income after housing costs. Boxes follow the legend order: unfeasible combined journey (5,535 neighbourhoods), detour exceeding 30 minutes (3,323), and the rest of England (169,689). Boxes show the 25th–75th percentiles, central lines the median, and whiskers the 2.5th–97.5th percentiles across neighbourhoods. Household income is assigned from MSOA estimates for the financial year ending 2023 (Methods).

In the South West, 10.9% of OAs had poor access, compared with fewer than 1% in London. The South West had approximately 92,700 people with estimated hearing need in these areas, compared with 3,200 in London (Fig. 3b).

Approximately 642,000 residents aged 65 or over lived in poor-access OAs, accounting for 23.8% of their population, compared with 18.1% elsewhere in England. Across the country, 6.2% of people aged 65 or over lived in poor-access OAs, compared with 4.8% of residents of all ages. In OAs with unfeasible combined journeys, 26.5% of residents were aged 65 or over, compared with 19.5% in OAs with detours exceeding 30 minutes (Fig. 4a).

The population-weighted income-deprivation rate was 15.9% in poor-access OAs, compared with 23.6% elsewhere in England. The older-person income-deprivation measure was also lower (10.8% versus 16.9%), while mean modelled household income after housing costs was similar (£36,100 versus £34,800). Within the poor-access category, however, income deprivation was higher in OAs requiring detours exceeding 30 minutes than in those with unfeasible combined journeys (21.7% versus 12.3%; Fig. 4c,f). OAs with unfeasible combined journeys also tended to have higher proportions of White residents and lower proportions of households without a car than OAs in the other two access categories (Fig. 4b,d). These are characteristics of the neighbourhoods rather than the individual travel circumstances of people with hearing need.

Adding National Rail services moved 842 OAs out of the poor-access category, representing 9.9% of its baseline estimated hearing need. Direct reachability also depended on departure time: 2,978 OAs, containing an estimated 141,000 people with hearing need, could reach a hearing-care location within 90 minutes in some weekday windows but not others. The national median direct journey time nevertheless remained 23 minutes across all five windows (Table 3). In a separate Saturday comparison restricted to commercial providers and assuming those services were open, 639 OAs lost reachability within 90 minutes relative to a sampled mid-week day (Wednesday, see Methods) while 154 gained it, although the median direct journey remained 24 minutes on both days.

**Table 3.** Direct reachability across weekday departure windows. Neighbourhoods reaching any hearing-care location within 90 minutes (%)

| **Region** | **Monday 09:00** | **Monday 11:00** | **Monday 13:00** | **Monday 15:00** | **Wednesday 11:00** | **Reachable in some windows only (n)** |
|---|---|---|---|---|---|---|
| South West | 91.5 | 90.8 | 90.6 | 89.8 | 90.8 | 832 |
| South East | 96.5 | 96.3 | 96.3 | 95.9 | 96.3 | 451 |
| East of England | 96.1 | 95.3 | 95.8 | 95.2 | 95.3 | 608 |
| Yorkshire & Humber | 96.8 | 96.5 | 96.6 | 96.0 | 96.5 | 310 |
| West Midlands | 97.6 | 97.2 | 97.4 | 96.7 | 97.2 | 361 |
| North West | 98.5 | 98.5 | 98.6 | 98.4 | 98.5 | 103 |
| East Midlands | 98.0 | 97.8 | 97.8 | 97.9 | 97.8 | 233 |
| North East | 98.6 | 98.6 | 98.6 | 98.1 | 98.7 | 79 |
| London | >99.9 | 100 | >99.9 | 100 | 100 | 1 |
| **England** | **97.1** | **96.8** | **96.9** | **96.5** | **96.9** | **2,978** |

Each departure window covers 60 minutes from the indicated time. Monday refers to 14 September 2026 and Wednesday to 16 September 2026. Travel combines scheduled bus, tram and ferry services with walking.

### Targeted expansion improves some journeys and leaves others unresolved

We simulated additional hearing-care services at existing pharmacy and optician branches. After excluding premises already associated with hearing-care provision, 10,506 branches remained as candidates. Of the estimated hearing need in poor-access OAs, 49.8% were within 3 km of a candidate branch and 67.0% within 5 km, measured in a straight line. These distances, however, did not establish reachability.

Branches were added sequentially, selecting at each step the location that enabled the largest additional number of people with estimated hearing need to leave the poor-access category. The sequence ended after 615 additions, when no remaining candidate produced a further reduction. The first 54 branches delivered 50% of the total reduction, and 267 delivered 90% (Fig. 5a). Early gains came predominantly from denser OAs with detours exceeding 30 minutes (78% across the first 54 branches), whereas later additions created newly feasible journeys in sparser areas. All 615 additions lifted 5,698 of the 8,858 OAs (approximately 234,000 people with need; 62.0% of baseline poor-access need) out of poor access (Fig. 5b).

**Figure 5.**
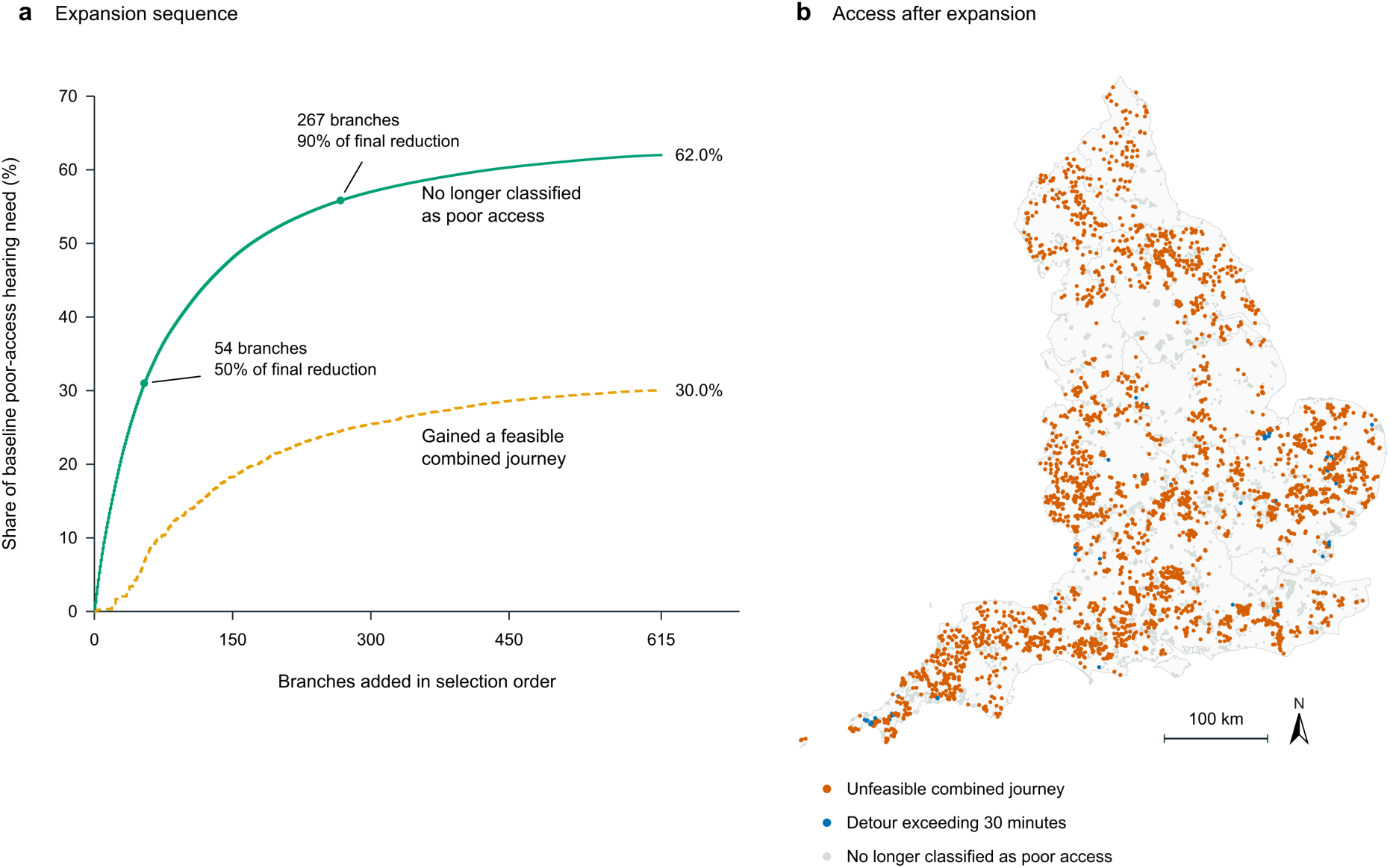
Expansion and remaining geographical barriers. (a) Cumulative estimated hearing need in neighbourhoods leaving the poor-access category (solid green) or gaining a feasible combined journey (dashed orange) as hearing-care services are added at existing pharmacy and optician branches. Both curves use estimated hearing need in the original 8,858 poor-access Output Areas (OAs) as their denominator and follow the same selection order, chosen to maximise the additional need leaving that category at each step. The labelled points at 54 and 267 branches mark 50% and 90% of the reduction achieved along the full sequence. Endpoint values are percentages of baseline need. (b) Access in the original poor-access OAs after all 615 additions. Poor access remains in 3,160 OAs, including the 42 that improve without leaving the category; 5,698 OAs leave it (grey). Orange denotes unfeasible combined journeys and blue denotes detours exceeding 30 minutes. The remaining OAs contain approximately 143,000 people with estimated hearing need.

Combined journeys became feasible in 2,437 of the 5,535 OAs where none had been possible before expansion. These OAs contained approximately 113,000 people with estimated hearing need, equivalent to 30.0% of baseline poor-access need (Fig. 5a). Among OAs initially requiring detours exceeding 30 minutes and with finite detours after expansion, the median detour fell from 37 to 3 minutes. Of the selected branches, 519 were within a ten-minute walk of at least three types of routine destination.

After expansion, 3,160 OAs (143,000 people with need) remained in poor access, almost all (140,000) with unfeasible combined journeys (Fig. 5b). Overall, expansion moved 99.1% of baseline need in OAs with detours exceeding 30 minutes (3,301 of 3,323) out of poor access, versus 43.9% in initially unfeasible OAs (2,397 of 5,535). Forty-two remaining OAs improved without leaving poor access, and for 96% of remaining need no candidate branch was reachable within 90 minutes.

## Discussion

### The convenience of combined journeys depends on destination choice

Our assessment shows that apparent widespread direct reachability of hearing care in England conceals barriers to combining appointments with routine journeys. Although 96.9% of neighbourhoods reached a hearing-care location within the 90-minute public-transport limit, 8,858 OAs (377,000 people with estimated need) still faced unfeasible combined journeys or detours exceeding 30 minutes. Even where direct access is possible, a one-way journey approaching this limit would impose a substantial burden when repeated for follow-up appointments. Linking 2,679 hearing-care locations with estimated need and journeys from 178,547 Output Areas provides, to our knowledge, the first national assessment of these dimensions together in England.

Earlier research has examined how healthcare access depends on the spatial and temporal organisation of routine activities.^18,19^ A recent public-transport study also found that access to individual amenities and access to clusters of routine activities can diverge.^22^ Our grocery-choice scenarios show how strongly combined-journey convenience depends on assumed shopping flexibility. Although providers and transport services remained unchanged, detour-minimising shops under flexible choice lay much farther from home than the nearest candidates (median 27 versus 8 minutes), meaning optimisation effectively assumes shopping can be reorganised around care. Restricting shops to within 15 minutes of home increased poor-access need from 5.8% to 37.4% and lengthened within-neighbourhood detours by a median of 20 minutes. Restricting grocery destinations affected access in two ways: it removed eligible shopping options for some neighbourhoods and substantially lengthened detours in many neighbourhoods where combined journeys remained feasible under both scenarios.

### High-street locations and different forms of poor access

High streets have long been centres of local activity and mixed land uses.^26^ Hearing care is part of this established geography: commercial providers cluster on high streets surrounded by everyday amenities far more often than NHS trust clinics do, placing care alongside routine errands even though the retail network was not planned around hearing need. Research on the reuse of English town-centre retail properties has identified healthcare co-location as a possible new use.^27^ An earlier national regulatory assessment of hearing-service choice used provider counts and drive-time proximity in selected English commissioning areas.^11^ Additional providers at an established centre may widen choice for people already able to reach it, without extending access to communities poorly connected to that centre. Our analysis adds a different test of accessibility: whether a hearing-care visit can be incorporated into a public-transport shopping journey, which provider counts or home-to-clinic driving times cannot establish.

Provision relative to hearing need appeared similar across whole local authorities grouped by density, although a marked gradient emerged between their less and more densely populated neighbourhoods. Administrative comparisons can consequently conceal gaps relevant to decisions about service locations. The journey findings also complicate a primarily rural interpretation: unfeasible combined journeys clustered in older, sparsely populated areas, whereas detours exceeding 30 minutes occurred in denser, more income-deprived neighbourhoods where median direct journeys were already 43 minutes, yet fitting care into shopping required substantially more travel. Repeated visits make these barriers particularly consequential for older residents. Although car use is common among older adults in England, poor health and limited transport resources are associated with difficulties reaching medical appointments.^4^ Our public-transport analysis therefore highlights potential barriers for people unable to rely on car travel. Focusing exclusively on sparse settlements would miss barriers in denser places, while deprivation-based targeting would overlook areas without feasible connections; neither criterion indicates which type of travel barrier needs addressing. Previous US audiology studies examined uneven provider supply and direct driving times.^28,29^ Our analysis identifies a further barrier: even where a provider is reachable, fitting care into a shopping journey can impose substantial additional travel.

### The potential and limits of targeted expansion

Research in Chile associated greater distance to hearing-aid follow-up care with abandonment and proposed investigating follow-up through a more extensive primary-care network.^8^ Our expansion scenario tests a related proposition in England across existing pharmacies and opticians: 54 branches delivered half the achievable gain, and 615 nearly eliminated dense-area detours exceeding 30 minutes while lifting 62.0% of baseline poor-access need. Healthcare location optimisation has previously been used to improve travel access,^30^ but this test was restricted to an existing retail estate and evaluated against combined-journey accessibility. Yet approximately 143,000 people remained in poor access, 96% beyond the 90-minute reach of any candidate branch – pointing to two distinct planning problems: prioritising retail branches and designing non-retail solutions where the estate cannot reach.

NHS England’s neighbourhood health-centre specification recommends places people already visit, with good public-transport connections,^31^ and the government’s high-street strategy encourages public bodies to consider town-centre premises.^13^ For hearing care, the expansion results identify retail premises that could improve access in some poor-access areas; where the existing estate remains out of reach, different service locations, transport connections or forms of continuing support would need consideration. The same framework could also assess clinic closures or relocations. More broadly, where ageing cities and regions decentralise repeat outpatient care into commercial centres, this trip-chaining framework can also be applied to other ongoing services such as optometry and chronic disease monitoring. In denser areas with detours exceeding 30 minutes, public-transport links connecting homes, clinics and shops need attention even when a provider is reachable. Appointment timing is relevant as well: 2,978 Output Areas could reach care within 90 minutes in some sampled weekday windows but not others, showing that accessibility assessments should consider appointment timing alongside location even when national medians appear stable.

The combined-journey measure selects candidate providers and shops to minimise additional travel, using independently routed legs rather than complete patient itineraries. Representative residential origins and a common walking speed cannot represent individual mobility and travel assistance, while the main measure excludes time spent at appointments and shops. A timetable-consistent sensitivity analysis incorporating appointment and shopping durations classified more of the sampled areas as having poor access, suggesting that the main model may underestimate barriers to completing combined journeys. Estimated hearing need reflects age-specific prevalence rather than individual diagnoses, and the expansion analysis does not measure clinical delivery or subsequent hearing-aid use. Moreover, because not all commercial locations hold NHS contracts, physical proximity overstates publicly funded access, and realising expansion gains would also require public commissioning. Observed destinations and appointment patterns would help establish how far those opportunities correspond to patients’ journeys.

For continuing hearing care, the number of providers and their direct travel times provide an incomplete account of geographical coverage. Proximity-based benchmarks such as the “15-minute city” evaluate amenities in isolation and miss how local routines intersect with specialist services. The grocery-choice scenarios show how assumptions about routine destinations change which neighbourhoods appear conveniently served, while the expansion test distinguishes areas where existing retail premises could help from those beyond their reachable extent. Assessing the journeys connecting homes, services and other activities offers a basis for targeting additional provision without assuming that established retail locations can meet every community’s needs.

## Methods

### Study population and analytical scope

The analyses cover 178,547 English Census 2021 Output Areas after 58 exclusions. An Output Area is treated as a neighbourhood, represented by a residential address. We assess direct travel time, the additional travel required to combine hearing care with shopping, and the proportion of neighbourhoods in each access category. In the direct-reachability, trip-chaining and departure-window analyses, percentages of neighbourhoods are calculated from counts of Output Areas. Estimated hearing-need totals sum the modelled counts for the relevant Output Areas, derived from Health Survey for England 2014 prevalence and Census 2021 age counts as described below.^25,32^ Ethical approval for the Health Survey for England 2014 was granted by the National Health Service Health Research Authority South Central – Oxford A Research Ethics Committee (reference 12/SC/0317); no separate institutional ethical approval was required for secondary analysis of anonymised survey records and publicly available aggregate statistics.

### Hearing-care locations

The NHS inventory combined the UKAS IQIPS accreditation register,^33^ Community Health Services waiting-list returns^34^ and verification of active English NHS trust websites. Commercial-provider records were created using public provider records (chain lists) and cross-verified with the December 2025 Ordnance Survey Points of Interest data.^35^ Locations within 150 m were consolidated after verification, retaining flags for co-located provider groups. The hearing-care location inventory also incorporated NHS-commissioned independent community clinics and other human-verified NHS sites. The completed inventory contains 2,679 unique locations, including 2,086 commercial, 529 NHS trust and 109 independently operated NHS-commissioned community locations, with 45 commercial/NHS trust overlaps. All sites have been manually verified for evidence of operation through publicly available information.

The inventory represents physical locations rather than clinicians, rooms or appointment capacity. Sessional venues also count as locations although services may operate only a few days per week. A commercial-provider label describes the provider setting, not a verified branch-level NHS contract.

### Estimated hearing need

Hearing need was defined using the Health Survey for England 2014 HearCheck measure: inability to hear 35 dB HL at 3 kHz in the better ear.^36^ We estimated sex-combined prevalence in eight age bands, from 16–24 to 85 and over, using individual survey responses and nurse-assessment weights.^25^ We multiplied each age-specific rate by the corresponding Census 2021 population in each Output Area and summed across age bands. Age counts came from the Census 2021 TS007A & B age categories.^32^

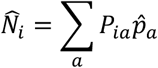

Here, *N̂_i_* is estimated hearing need in Output Area *i*, *P_ia_* is its population in age group *a*, and *p̂_a_* is the corresponding survey-estimated prevalence.

The national estimate is 6.48 million people; the survey-based interval of 6.12–6.84 million reflects uncertainty in the prevalence estimates. Variation between neighbourhoods arises from population size and age composition.

### Provision density and provision relative to need

We compared provision and estimated need using two nested geographies. Middle Layer Super Output Areas (MSOAs) are Census statistical areas containing groups of Lower Layer Super Output Areas (LSOAs), which in turn contain Output Areas. MSOAs generally contain 5,000– 15,000 residents.^37^ Local authority districts (LADs) are larger administrative areas containing MSOAs. In England, this geography includes non-metropolitan districts, metropolitan districts, London boroughs and unitary authorities. We used 6,856 English MSOAs defined by the ONS December 2021 full-resolution, coastline-clipped boundaries (BFC V7),^38^ linked to 309 LADs.^39^

Estimated hearing need was summed from all 178,605 English Census 2021 Output Areas, including the 58 excluded from routing. All 2,679 unique service locations were assigned to MSOAs by point-in-polygon matching. Census 2021 total resident populations and estimated hearing need were divided by MSOA area in square kilometres to calculate population density and hearing-need density, respectively. LAD populations, need, locations and areas were obtained by summing constituent MSOAs. We ranked MSOAs nationally by population density and divided them into five approximately equal-sized groups of areas. For each group, locations per 10,000 people with estimated hearing need were calculated as 10,000 times the summed location count divided by summed estimated need.

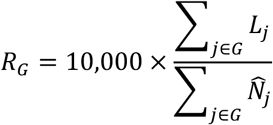

Here, *R_G_* is the number of locations per 10,000 people with estimated hearing need in density group *G*. For each constituent area *j*, *L*_j_ is its location count and *N̂*_j_ is hearing need summed across its Output Areas. Areas are MSOAs or LADs, according to the comparison.

To examine variation within local authorities, we ranked MSOAs separately within each LAD, divided them into five approximately equal-sized groups and pooled the corresponding groups across England before calculating the same ratios. This comparison covered 307 LADs (City of London and Isles of Scilly were excluded because each contained one MSOA). We also grouped all 309 LADs into population-density fifths and calculated ratios from summed locations and need within each fifth. Each comparison therefore used its own density ranking.

### Routine destinations and walking co-location

Grocery premises, pharmacies, post offices and general practices were extracted from the December 2025 edition of Ordnance Survey Points of Interest.^35^ Records describing the same premises were consolidated, and identified errors were addressed during data cleaning. Grocery candidates include supermarket-chain stores and qualifying convenience premises. A hearing-care location was classified as walk-bundled where at least three distinct destination classes lay within a ten-minute routed walk at 3.6 km/h. The same definition was applied to shortlisted expansion locations.

### Direct travel times

Travel times were calculated with R5^40^ through r5py^41^ using regional cleaned national road networks based on Ordnance Survey Open Roads^42^ and public-transport timetables from the Bus Open Data Service.^43^ The principal network includes bus, tram and ferry services. Each routing origin was the residential address (identified by its Unique Property Reference Number, UPRN) closest to the address-weighted centroid of its Output Area.^44,45,46^ The reference window begins at 11:00 on Wednesday 16 September 2026, with travel times summarised by the median across departures in a 60-minute window. Routing includes access and egress walking, waiting and transfers, assumes a walking speed of 3.6 km/h, and applies a 90-minute maximum journey time. Median direct travel times were calculated among neighbourhoods with a feasible journey to the provider group being assessed.

External comparison with Google Routes^47^ used 296 pairs in the North East and found a correlation of 0.895, mean bias of +1.5 minutes and mean absolute error of 5.2 minutes.

### Potential trip chaining

For each neighbourhood we considered the five closest hearing-care locations and up to ten grocery destinations: the five closest grocery premises and the five closest supermarket-chain stores, ranked by modelled travel time. Two visit orders were evaluated. For hearing first, the detour equals travel from home to hearing plus hearing to shop, minus home to shop. For shopping first, it equals shop to hearing plus hearing to home, minus shop to home. We selected the smallest eligible detour across pairs and orders. The common leg of the corresponding grocery-only round trip cancels in each comparison.

Let *t_xy_* denote modelled travel time in minutes from *x* to *y*, with *i* denoting the neighbourhood’s routing origin, ℎ a hearing-care location and *s* a grocery destination. The hearing-first (H) and shopping-first (S) detours are:

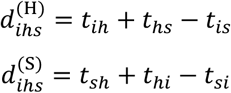

The minimum additional travel for neighbourhood *i* is:

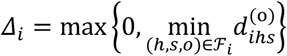

Here, ℱ*_i_* contains the candidate site–shop combinations and visit orders with all required routed legs available and the scenario’s shopping restriction satisfied; *o* denotes H or S. If ℱ*_i_* is empty, combined journeys are unfeasible.

Legs were routed independently within the same departure window, without appointment or shopping dwell time. The metric therefore represents potential additional travel, not the duration of a continuous observed round trip. A zero value indicates no positive additional travel under this measure. Each leg is subject to the routing limit.

The main scenario applies no additional home-to-shop restriction to the routed candidate set. Alternative scenarios restrict grocery destinations to within 45, 30, 25, 20 or 15 minutes of home. Median detours were calculated among neighbourhoods with a feasible combined journey.

For the same-OA comparison, we included OAs with feasible combined journeys under both flexible and 15-minute grocery choice. We then calculated the median and interquartile range of within-OA detour increases and the proportion crossing from a detour of at most 30 minutes to more than 30 minutes.

### Travel time thresholds

We treated the travel-time thresholds as operational definitions. A survey of adults aged 65 years and over in the USA reported median maximum stated willingness to travel of 67.5 minutes for primary care and 127.5 minutes for specialist care before delaying or forgoing care.^48^ Rural Australian evidence also shows that travel tolerance differs between closely and sparsely settled communities.^49^ In view of this variation, we retained a permissive 90-minute routing limit per leg to capture potential geographical access. These findings do not identify 90 minutes as a uniquely supported cutoff or establish its acceptability for hearing-care journeys by public transport and walking.

For combined journeys, we used a detour exceeding 30 minutes relative to the corresponding grocery-only journey to identify substantial additional travel burden. A Canadian choice experiment found that primary-care options involving more than 30 minutes of travel were less attractive,^50^ while observed hospital choices for breast cancer surgery in England showed strong sensitivity to additional travel beyond the nearest hospital.^51^ These studies support the behavioural importance of travel burden but do not validate a 30-minute hearing-care detour threshold: the former assessed travel to a clinic, and the latter assessed additional car travel for surgery. Neither threshold was interpreted as an established acceptability limit for hearing care.

### Access categories and population profiles

We classified each Output Area as follows:

- **Poor access: unfeasible combined journey.** No hearing-care location was reachable within 90 minutes, or hearing care and an eligible grocery destination were reachable but no combined journey was feasible.
- **Poor access: detour exceeding 30 minutes.** A feasible combined journey required more than 30 additional minutes.
- **No eligible grocery destination.** Hearing care was reachable, but no eligible grocery destination existed. These areas were reported separately and excluded from poor access.
- **Outside the poor-access category.** A feasible combined journey required at most 30 additional minutes.

Population profiles use Census 2021 Output Area data. The Census tables provide percentages for age (TS007B), household deprivation (TS011), ethnic group (TS021), general health (TS037) and disability (TS038). Sex and total resident counts come from TS008; household totals and car availability come from TS045.^32^ Income deprivation and Income Deprivation Affecting Older People (IDAOPI) rates come from the English Indices of Deprivation 2025 and are assigned to Output Areas through their 2021 LSOA codes.^52^ Modelled mean equivalised annual disposable household income after housing costs comes from the ONS small-area income estimates for the financial year ending 2023, linked through the parent MSOA.^53^

For population summaries within each access category, we weight Output Area percentages for age, sex, ethnicity, health, disability and income deprivation by total residents. Household-deprivation and car-availability percentages, and mean household income, are weighted by household totals. The older-person income-deprivation rate is weighted by residents aged 65 and over, estimated from each Output Area’s total population and TS007B age shares, as an approximation to its published 60-and-over population. Full profiles distinguish category composition from the proportion of each population group living in poor-access neighbourhoods.

Figure 4 compares neighbourhood distributions across three access categories: unfeasible combined journey, detour exceeding 30 minutes, and all other analysed neighbourhoods. For each of 17 characteristics, we calculated the median and the 2.5th, 25th, 75th and 97.5th percentiles using linear interpolation.

### Departure windows and sensitivity analyses

Threshold sensitivity analyses used the reference window and all 178,547 analysed OAs. We summarised direct access to any hearing-care location within 45, 60 and 90 minutes (Supplementary Table 2). Under flexible grocery choice, we recalculated poor access using detour thresholds of 15, 30 and 45 minutes, retaining OAs with unfeasible combined journeys in the poor-access category and reporting OAs without an eligible grocery destination separately (Supplementary Table 3). OA percentages used all analysed OAs as the denominator; hearing-need percentages used total estimated need in those OAs. These analyses varied the access classifications while holding the 90-minute routing limit per leg fixed; they did not assess journeys beyond that limit or rerun the expansion scenario.

Direct access was calculated for five weekday windows: Monday 14 September at 09:00, 11:00, 13:00 and 15:00, and Wednesday 16 September at 11:00. The analysis counts the windows in which a site can be reached within 60 or 90 minutes. A Saturday 19 September 11:00 comparison uses commercial hearing-care locations only, under the same conditions as Wednesday, and assumes those services are open.

A hearing-care location sensitivity check compared five candidates with ten candidates on 4,431 sampled neighbourhoods. Access classifications agreed for 99.98% of sampled neighbourhoods, supporting the use of five candidates.

A timetable-consistent sensitivity analysis incorporated a 30-minute hearing appointment and 20-minute shopping stop. Among 1,703 sampled neighbourhoods, the number classified as having poor access increased from 169 to 254–269, depending on how onward departures were rounded to the five-minute routing grid. Among neighbourhoods with feasible combined journeys under both calculations, the median change in detour was −1 to 0 minutes.

Rail sensitivity added the National Rail timetable^54^ and re-evaluated both visit orders for the 8,858 original poor-access neighbourhoods. We retained the bus-based network and reference window for the main access and expansion analyses.

### Expansion scenario

Candidate branches were selected from optician and pharmacy premises not already identified as providing hearing-care services. Data cleaning and consolidation yielded 12,398 premises. Excluding those within 150 m of a location in the hearing-care location inventory left 10,506 candidates.

We routed journeys between the baseline (flexible-shopping) poor-access neighbourhoods and candidate destinations in the same departure window and routing settings for both visit orders. To align candidate eligibility with the five-site limit used for existing provision, a branch was eligible for a neighbourhood only if its direct travel time from home did not exceed that of the fifth-quickest existing hearing-care location. Where fewer than five existing sites were reachable, the eligibility limit was 90 minutes. For each neighbourhood, the result after expansion was the lowest detour available across its baseline options and eligible selected branches. Straight-line distances were calculated separately as measures of proximity for later validation.

Branches were selected using a greedy procedure. At each step, we selected the branch that enabled the largest additional number of people with estimated hearing need in the current poor-access neighbourhoods to obtain a feasible combined journey with a detour of at most 30 minutes. Each neighbourhood’s estimated need contributed to the selection gain only when it first left the poor-access category. Selection continued until no remaining candidate produced a further gain, giving a sequence of 615 branches. While the intermediate selection order reflects the greedy heuristic, continuing until no further gain remains means the final 62.0% reduction represents the full reachable ceiling of the candidate estate. At each step, we recorded the estimated hearing need in neighbourhoods leaving the poor-access category and in neighbourhoods gaining a feasible combined journey. Both outcomes were summarised as shares of estimated hearing need in the original poor-access neighbourhoods and followed the same selection order. The 50% and 90% milestones refer to the total reduction in poor-access need achieved along this sequence. Improvements and remaining need were calculated for the fixed baseline population. The scenario did not model changes in clinic capacity, eligibility for care, appointment timing or clinical uptake.

## Data availability

Public source datasets used in this study are openly available from their respective providers, including Census 2021 topic summaries and boundaries (Office for National Statistics / Nomis), English Indices of Deprivation 2025 (MHCLG), ONS small-area income estimates, Bus Open Data Service timetables (Department for Transport), OS Open Roads, OS Open UPRN, UKAS IQIPS accreditation records and NHS England waiting-list returns. Access to Health Survey for England 2014 (UK Data Service, study 7919), Ordnance Survey Points of Interest, Ordnance Survey AddressBase Premium, OS National Geographic Database Functional Areas and National Rail timetables is subject to third-party registration or licensing terms and therefore cannot be redistributed directly by the authors. Non-restricted derived outputs supporting the findings and figures are available from the corresponding authors upon reasonable request prior to publication and will be deposited in a public repository with a permanent DOI upon publication.

## Code availability

Custom analysis scripts and configuration files used to compile the datasets, run the R5 routing and trip-chaining models and perform the expansion simulation are available from the corresponding authors upon reasonable request prior to publication and will be made publicly available via GitHub upon publication.

## Acknowledgements

K.K. and L.V. have been supported by UK Research and Innovation for the Healthy Urban Places consortium (grant reference MR/Y022785/1) as part of Population Health Improvement UK (PHI UK), a national research network which works to transform health and reduce inequalities through change at the population level. We thank Chirag Sharma for assistance with manual verification of the hearing-care location dataset.

## Author contributions

D.H. and K.K. conceptualised the study and developed the methodology. D.H. curated the data, developed the software, performed the formal analysis and produced the visualisations. D.H. and K.K. wrote the original draft of the manuscript. All authors contributed to reviewing and editing the manuscript. K.K. supervised the research. All authors read and approved the final manuscript.

