## Supplementary Tables and Figure. for "Routine journeys reveal geographical inequalities in access to hearing care in England"

*Correspondence: demin.hu@ucl.ac.uk; k.krenz@ucl.ac.uk


### Supplementary Information

**Supplementary Table 1 | Access categories under flexible and 15-minute grocery choice.**

| Access category | Flexible grocery choice<br>OAs | Flexible grocery choice<br>Estimated need | 15-minute limit<br>OAs | 15-minute limit<br>Estimated need |
| --- | --- | --- | --- | --- |
| Unfeasible combined journey | 5,535 | 253,180 (3.9%) | 6,081 | 279,048 (4.3%) |
| Detour exceeding 30 minutes | 3,323 | 123,648 (1.9%) | 57,393 | 2,142,459 (33.1%) |
| Poor access subtotal (preceding two rows) | 8,858 | 376,828 (5.8%) | 63,474 | 2,421,507 (37.4%) |
| No eligible grocery destination (reported separately) | 24 | 1,201 (<0.1%) | 25,667 | 1,112,554 (17.2%) |

Percentages use the total of 6,477,213 in the 178,547 analysed OAs. Counts are rounded to the nearest person. OAs with reachable hearing care but no eligible grocery destination are reported separately from poor access.

**Supplementary Table 2 | Sensitivity of direct access to the travel time threshold.**

| Direct-access threshold (min) | OAs within threshold, n (%) | Estimated hearing need outside threshold or without a feasible route, n (%) |
| --- | --- | --- |
| 45 | 154,200 (86.36%) | 1,090,159 (16.83%) |
| 60 | 165,138 (92.49%) | 614,143 (9.48%) |
| **90 (main)** | **173,031 (96.91%)** | **252,336 (3.90%)** |

Direct access is the modelled travel time from the representative residential origin to the quickest hearing-care location, regardless of provider group, for departures between 11:00 and 12:00 on 16 September 2026. OA percentages use all 178,547 analysed OAs. Need counts are rounded to the nearest person.

**Supplementary Table 3 | Sensitivity of poor combined access to the detour threshold.**

| Detour threshold (min) | OAs with a feasible detour above threshold, n | Total poor-access OAs, n (%) | Estimated hearing need in poor-access OAs, n (%) |
| --- | --- | --- | --- |
| 15 | 13,658 | 19,193 (10.75%) | 725,567 (11.20%) |
| **30 (main)** | **3,323** | **8,858 (4.96%)** | **376,828 (5.82%)** |
| 45 | 634 | 6,169 (3.46%) | 279,362 (4.31%) |

The flexible grocery choice scenario and reference window are held fixed. Detour is additional travel relative to the corresponding journey to the same grocery destination without hearing care. Poor access comprises OAs with a feasible detour greater than the stated threshold plus 5,535 OAs with unfeasible combined journeys. The latter group is unchanged across rows because the routing limit remains 90 minutes per leg. Need counts are rounded to the nearest person.

**Supplementary Figure 1 | Same-OA detour comparison.**

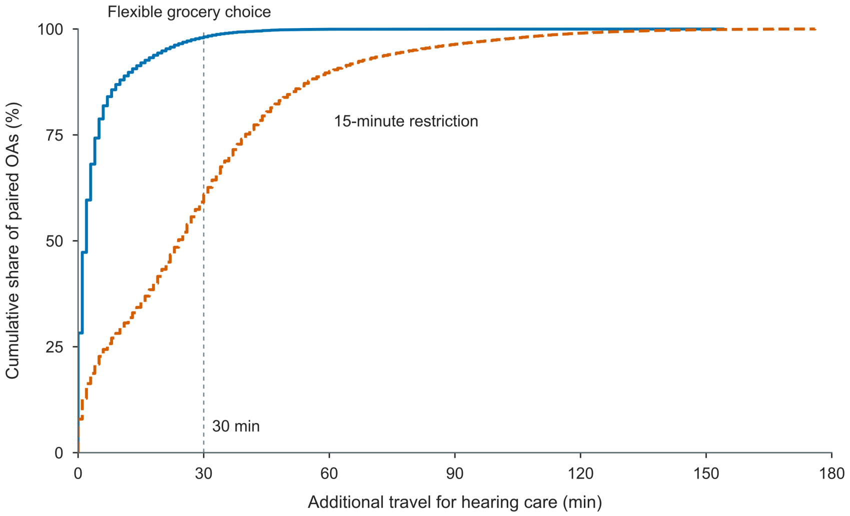


Cumulative distributions of additional travel for hearing care under flexible and 15-minute grocery choice, for the same 146,799 OAs with feasible combined journeys in both scenarios (82.2% of all analysed OAs). Median detours were 2 and 24 minutes, respectively; the median within-OA increase was 20 minutes (interquartile range, 4–35). Of the paired OAs, 54,672 (37.2%) shifted from a detour of at most 30 minutes to more than 30 minutes. The vertical line marks the 30-minute threshold. OAs with unfeasible combined journeys in either scenario were excluded.
